# Dorsolateral prefrontal to premotor cortex connectivity predicts movement-evoked chronic musculoskeletal pain

**DOI:** 10.64898/2026.12.11.26370260

**Authors:** Sarah M. Margerison, Destin Rothe, Maya Maurer, Hendrik Santosa, Ajay D. Wasan, Theodore J. Huppert, Benedict J. Alter

## Abstract

Pain during movement limits function and contributes to disability in chronic musculoskeletal pain. Although the sensorimotor and frontal cortex likely contribute to movement-evoked pain (MEP), their role in clinically relevant movement like walking remains poorly understood due to technical limitations with many neuroimaging modalities. In this observational study, we assessed the role of the sensorimotor and frontal cortex in MEP. Fifty-four patients with knee osteoarthritis (KOA) and 27 controls completed a 6-minute walk test including pain assessment and concurrent brain imaging with functional near-infrared spectroscopy. Because MEP is defined as a pain increase during movement, we expected functional connectivity (FC) to change between the beginning and the end of the walking test. We assessed FC change between the first and last two minutes of walking while controlling for cardiopulmonary noise and movement artifact. KOA participants were divided by knee pain increase during walking (MEP: n=20, vs. no MEP: n=29). Participants with MEP showed altered FC involving dorsolateral prefrontal and premotor cortices compared to participants without MEP. When participants were divided by pain reported at rest, a common assessment method, sensorimotor FC changes were observed. These findings remained significant when controlling for functional ability. Findings indicate that knee pain at rest impacts sensorimotor connectivity, while MEP is associated with dlPFC-PMC connectivity changes, suggesting unique mechanisms underlying MEP.

**Perspective:** This article finds differences in functional connectivity change of the prefrontal and sensorimotor cortex during walking based on presence or absence of movement-evoked pain and changes in sensorimotor regions based on resting pain levels, highlighting unique neural correlates of clinically relevant movement-evoked pain.

## Introduction

Pain exacerbation during bouts of movement, i.e. movement-evoked pain (MEP), is a hallmark of chronic musculoskeletal pain associated with worse pain and disability.[11,77,78,84] However, mechanisms underlying MEP are poorly understood, limiting progress on its treatment. Peripheral factors, including joint degeneration, have been a focus of study but do not correlate well with MEP.[15,23] Preclinical studies suggest contributions to MEP-related behavioral changes across the central nervous system, including the cerebral cortex.[32,53,54,59,70,81] Results of quantitative sensory testing in patients with MEP confirm these preclinical observations, as dynamic tests reflecting central nervous system activity display stronger associations with MEP than those measuring specific peripheral nerve fiber types.[27,41] However, even dynamic tests like temporal summation and conditioned pain modulation[61,67] display only weak to moderate associations with MEP.[34,51,66] These findings highlight a gap between preclinical observations implicating CNS mechanisms and measures of central pain processing in human subjects.

To address this gap, functional MRI (fMRI) has been used to elucidate brain changes in patients with musculoskeletal pain. This methodology has identified differences in brain activity between patients with musculoskeletal pain and healthy individuals at rest and during experimentally-induced pain.[4,5,7,22,50,76] While both experimentally-induced pain and clinical pain are associated with activation of primary and secondary sensory cortices and the prefrontal cortex,[4,76] clinical pain at rest is associated with stronger activations of limbic and prefrontal regions as well as changes in functional connectivity of various brain regions.[5,6,28,46] This difference illustrates the need for neuroimaging paradigms that more directly measure clinical pain. However, fMRI cannot record brain activity during weight-bearing movement, limiting its utility in capturing neural correlates of MEP. Given that MEP and resting pain are only weakly to moderately correlated,[66] they may involve different neural processes, highlighting the need to further understand neural activity underlying MEP. [11]

Functional near infrared spectroscopy (fNIRS) is a portable alternative to fMRI which allows the measurement of brain activity during movement, including pain-inducing tasks. fNIRS takes advantage of specific light absorption spectra of oxygenated and deoxygenated hemoglobin (HbO, HbR, respectively) to estimate neural activity from local changes in concentrations of these hemoglobin species.[2,40,88] fNIRS has been used to successfully measure cortical activity during movement-based tasks,[35,36,85] making it well suited to measure neural signals associated with MEP. In addition, the use of functional connectivity (FC) to measure temporal changes in MEP allows for improved understanding of MEP as a dynamic process in the setting of naturalistic behaviors encountered in daily life.[11,71]

In this study, we tested the hypothesis that movement-evoked pain would be associated with distinct cortical activity patterns, suggesting that MEP arises from unique cortical processing. To do this, we examined brain activity changes during the six-minute walk test (6MWT), a standardized walking test [18] which commonly evokes pain in knee osteoarthritis (KOA) [84] and compared changes in functional connectivity (FC) associated with MEP, defined as an increase in knee pain from baseline. KOA was chosen as a clinical model because walking pain is common and associated with functional limitation, highlighting its clinical importance.[25,38,65] We recruited KOA patients and controls matched by age, gender, and body habitus and subdivided patients by the presence or absence of MEP. We also examined changes in FC in the context of reported pain at rest, a common clinical measure. Neural activity while walking was collected with fNIRS and compared across patient subgroups and pain-free controls, while accounting for physiologic noise due to exercise. We found that connectivity change between prefrontal and motor regions differentiated patients based on presence of MEP, while connectivity change among sensorimotor regions differentiated patients based on presence of resting pain.

## Methods

### Regulatory information, participant recruitment, and participant enrollment

Participants in this observational study were part of a cohort previously reported by Alter et al.[3] (ClinicalTrials.gov NCT05003323, University of Pittsburgh Institutional Review Board Study #20060254). All participants were between 45 and 80 years old, were able to read and write English, and provided consent to all procedures. Pain-free participants had no history of chronic pain and no pain at the time of enrollment.

Participants in the KOA groups were required to have KOA as the primary pain diagnosis and knee joint degeneration of Kellgren-Lawrence grade 2 to 4 as determined by posterior-anterior weight-bearing x-ray. Clinical pain diagnosis was determined by physician evaluation (BJA). Participants with any level of pain were enrolled. Those currently treating pain with opioids or antidepressants, with unstable systemic illness, who were currently pregnant, were unable to walk without assistance, had a history of brain surgery or open surgery of the knee, had radiofrequency nerve ablation in the knee, had arthroscopic surgery within the last three months, or had protein rich plasma treatment, hyaluronic acid injection, or intraarticular steroid injection within last 30 days were excluded. Additional information regarding participant recruitment and enrollment information have been previously reported in Alter et al.[3]

Three participants in the pain-free control group and 19 participants with KOA were excluded from this analysis, resulting in 27 total pain-free controls and 54 total patients with KOA for analysis. All excluded participants were able to complete the study protocol; however, fNIRS data could not be included in the analysis due to issues with fNIRS data recording. Additionally, 5 participants whose pain reduced while walking were excluded from the analysis as this subgroup was too small to include in analyses.

There were no differences between the participants with missing data and those included in the analysis in terms of gender distribution or mean age, BMI, or response to the walking task (**Supplemental Table 1**). Control participants were age, sex, and BMI matched to the patient participants with the goal of achieving three groups of approximately the same size.

The sample size used was based on the number of participants required to identify differences in sensory testing in KOA, however the number of participants analyzed in this study is in line with other fNIRS studies investigating KOA.[3,49]

#### Patient involvement in research

Concurrently with data collection, the research team participated in the University of Pittsburgh CTSI-supported Community Engagement Studio, where eight community members with knee OA discussed fNIRS during walking as a tool which could be used to personalize treatment selection. Panel members overwhelmingly indicated they would welcome testing to guide treatment selection even if it involved some pain.

### Study group assignment

Patient participants were grouped by the presence of MEP based on pain increase during the walk task (“Increaser”, n=20; and “Stable”, n=29). Participants who reported any increase in self-reported pain on the 11-point numeric rating scale (NRS) from before to after the six-minute walk test were placed in the Increaser group, while patients without a change in symptoms were placed in the Stable group. Similar to prior neuroimaging work,[5,7,14] patient participants were also grouped by presence of knee pain at rest just prior to the walk test (Resting Pain group, RP+, n=27, and No Resting Pain group, RP-, n=27).

### Questionnaires

Participants completed surveys collecting information about demographics, medical history and psychometric information. Participants completed the Knee Injury and Osteoarthritis Outcome Survey (KOOS),[69] the Patient-Reported Outcomes Measurement Information System (PROMIS) physical function scale,[30,31] the PROMIS pain intensity scale, and the Pain, Enjoyment of Life, and General Activity (PEG) scale.[45]

### Performance of the six-minute walk test

The six-minute walk test (6MWT) is a standardized test of aerobic capacity that is recommended for patients with KOA to assess functional status[17,18] and, more recently, movement-evoked pain.[43,55,84] The 6MWT was performed (**Figure 1A**) in a straight hallway walking between two cones placed 83.5 feet apart for six minutes, with verbal encouragement given at each minute. Distance walked was calculated by counting the number of laps completed and measured in feet. For partial laps, the distance walked was measured with a measuring wheel. Immediately before and after the 6MWT, participants were asked to rate pain intensity on their index knee using the NRS. (“How would you rate your current knee pain using a scale where zero means no pain and ten means the most intense pain imaginable?”) After completion of the test, they rated their current pain using the same scale. Brain activity was measured throughout the task using fNIRS.

**Figure 1:**
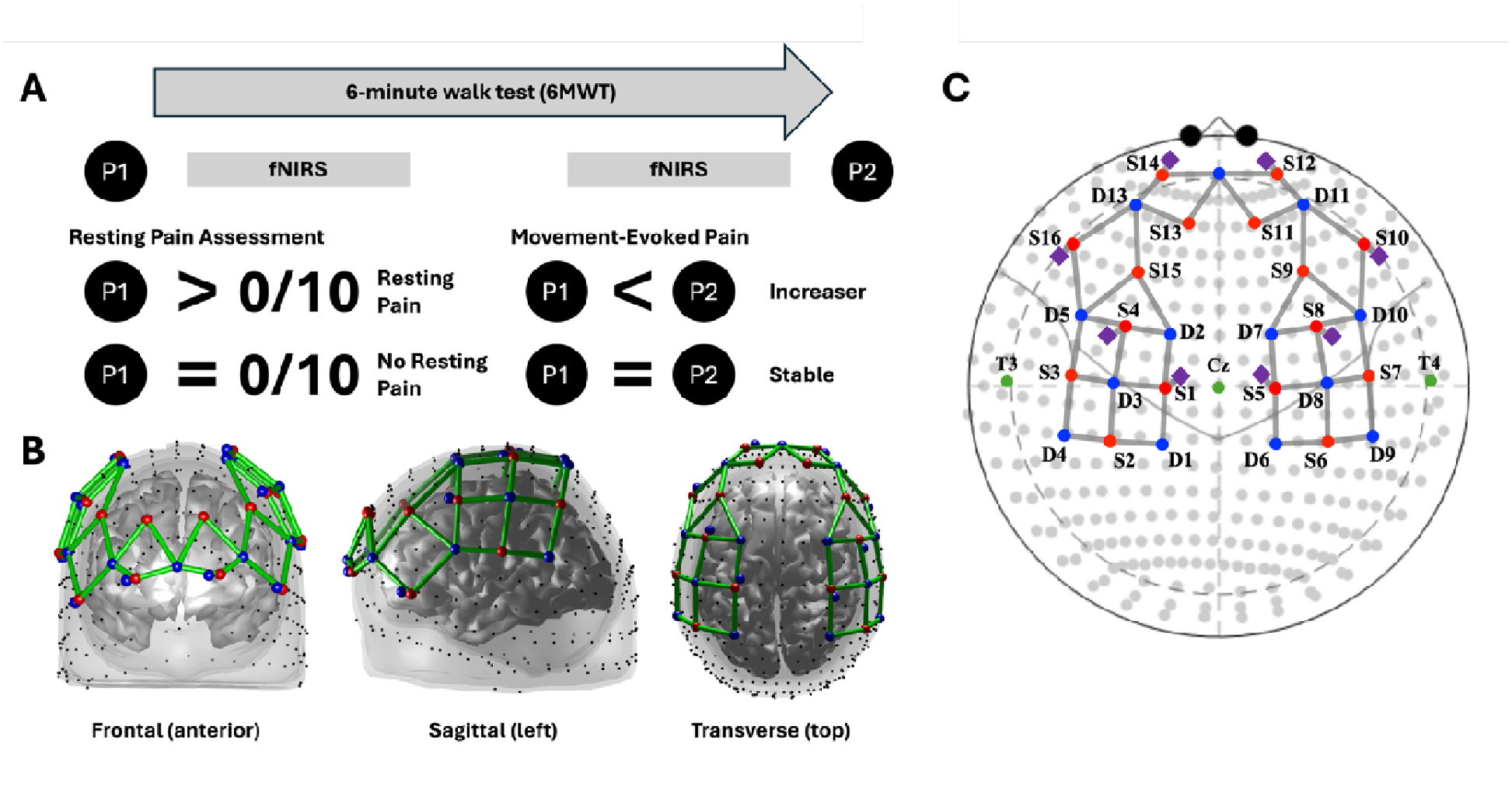
Study organization. A. Participants were asked to rate average pain while resting prior to the start of the six-minute walk test (6MWT) and then performed the 6MWT while brain activity was monitored with functional near-infrared spectroscopy (fNIRS). Epochs representing the first and final two minutes of the test were used in analysis, omitting the first and last 30 seconds to avoid periods where participants were not consistently moving. Pain ratings were collected at the beginning and end of the test and participants were divided based on presence of pain during the resting assessment and by Movement-evoked pain during walking. B. Three-dimensional representation of the probe montage (sources in red, detectors in blue, and channels in green) displayed on the Colin27 brain to illustrate cap fit. C. Probe montage including source probes (red), detector probes (blue), short separation detectors (purple diamonds), and channels (gray lines) in 10-20 space. Nasion is up

### fNIRS data collection, processing, and analysis

fNIRS infers brain activity by estimating changes in concentrations of oxy- and deoxygenated hemoglobin in the cortex with infrared light.[2] Emitter and detector optode pairs are used to measure the amount of light that is absorbed by hemoglobin in the local cortical tissue. A modified Beer-Lambert law is used to estimate the concentration of oxygenated (HbO) and deoxygenated hemoglobin (HbR) in the cortex over time.[44] fNIRS depends on coupling between neural activity and local hemodynamic changes to estimate neural activity using changes in HbO (which increases with neuronal activity) and HbR (which decreases with neural activity).[64] Each emitter-detector pair forms a channel and changes in HbO and HbR measured at this channel are estimated as located at midway between the two optodes at a depth of about half the distance between the optode pair. Short-separation channels primarily capture signals from superficial tissues and reflect hemodynamic changes that result from non-neural sources. These channels can be used to control for non-neural noise and are especially important for tasks which may cause a physiological response.[73] In addition to physiologic changes due to exercise, pigmentation in hair and skin, as well as hair thickness, can impact the fNIRS signal detected.[86] However, this impact is minimized as primary comparisons for the analysis were performed within subjects, where the impact of pigmentation and hair thickness will remain constant.

A NIRSport2 (NIRx, GmbH, Berlin, Germany) continuous fNIRS system was used to collect fNIRS data during the walking task. Participants wore the NIRSport2 amplifier on their back affixed with shoulder straps similar to a backpack during the walk test, which weighed a total of 4 kg. A montage of 42 long distance channels for cortical activity and 8 short separation channels to estimate non-neural noise were distributed across the bilateral frontal and sensorimotor cortices (**Figure 1B and 1C**). These regions were chosen because prior work has implicated primary and secondary sensory cortices and PFC in experimental and clinical pain.[2,4,76] During pain with movement in an experimental muscle injury model, motor regions including the primary motor cortex (M1) and the supplemental motor area are activated as well.[57,89] The montage used in this study allows measurement of the key cortical regions we expected to respond to MEP related to the 6MWT.

Data was collected at a sampling rate of 7.8125 Hz from 760 and 850 nm wavelengths to capture both HbR and HbO (respectively) and minimize absorption by other chromophores. Once the headcap was positioned appropriately on the participant, the NIRx Aurora software was used to optimize signal quality. When poor signal quality was detected, hair was parted under the involved optode and the optimization process was repeated. Event markers were inserted into the data when the 6MWT began and ended.

#### fNIRS data processing

fNIRS data processing and analysis were performed using the Brain AnalyzIR toolbox[72] on MATLAB 2025a (The Mathworks Inc, Natick, MA; **Figure 1C**). Raw data was resampled to 1 Hz, then data was converted to optical density (“OpticalDensity” module), [HbO] and [HbR] (“BeerLambertLaw” module), and a short separation filter was applied to remove data related to non-neural sources (“ShortDistanceFilter” module).[47] The data was then trimmed to create two blocks: one representing the walking period from 30 seconds to 2.5 minutes of the 6MWT and a second reflecting 3.5 minutes to 5.5 minutes into the 6MWT. This epoch length was selected to maximize power while also maintaining a difference between the start and end of the test. The two-epoch design was chosen to limit impact of movement artifact in the analysis, as movement artifact is expected to remain constant across the 6MWT. Thus, calculating a change in connectivity between the first and last 2 minutes of the walk test would limit the effect of motion artifact on results. This analysis approach also enables measurement of the dynamic nature of MEP. The first and last 30 seconds of the 6MWT were excluded from the analysis to omit time periods with probable noise due to the start and end of the test (gait acceleration and deceleration) where participants’ walking speeds were less constant.

#### Functional connectivity analysis

In fNIRS, functional connectivity (FC) is a measure of how related two channels are in time and is interpreted as reflecting communications (such as simultaneous activity) between two sources, either directly (neurons from one region synapse on the other region) or indirectly (both regions share connections with a third region).[24,80] A FC analysis was performed using robust correlation of whitened fNIRS data. fNIRS data includes multiple physiological sources of autocorrelated information (e.g. cardiac artifact and respiratory artifact) which exist mostly in specific frequencies of the channel spectra. Data whitening is a physiological noise correction for this autocorrelated activity to reduce the likelihood of artifacts and spurious findings.[71] Robust correlation was used to account for outliers in the data due to motion artifacts. In short, extreme outliers were downweighted in an iterative process which was repeated until convergence of the resulting model.[71] This analysis pipeline has been previously validated for FC analysis of fNIRS data.[47]

For the analysis of MEP, once FC was estimated, differences in connectivity between the first and last two minutes of the 6MWT were determined for each subgroup based on presence or absence of MEP (Increaser, Stable, and Control) to determine changes in FC associated with walking. This modeling approach has face validity, since MEP is defined by increasing pain from the beginning to the end of the walk. Therefore, relevant brain activity should also reflect change between the beginning and end of the walk.

We used a mixed effects connectivity model with group and epoch (beginning versus end of the 6MWT) as fixed effects and subject as a random effect to assess the interaction between the effect of walking and pain, operationalized as MEP group. This interaction is interpreted as the difference in degree of connectivity change associated with prolonged walking between groups. Negative connectivity values represent a smaller change than the reference group and positive connectivity values represent a larger change than the reference group. To account for multiple comparisons and changes in physiology which may impact cortical perfusion during the 6MWT, permutation testing was performed across MEP subgroups. Specifically, a null distribution of connectivity strengths for each comparison was calculated by randomly allocating participants to the three groups (Increaser, Stable, Control) 10,000 times. Because membership was shuffled by group, the null distribution resulting from the permutation testing accounts for the overall physiologic change (including comorbidities which may impact changes in blood flow during exercise and differences in vascular behavior due to age or sex) between the first and second epoch of the walk test, assuming physiologic changes due to walking were similar between groups. All connections with resulting adjusted *p* values less than 0.05 are reported.[52] The Brain AnalyzIR toolbox calculates partial *R*, *t*, and *z* values for each connection in the FC analysis. Connectivity strengths across all channels were calculated for both HbO and HbR.

Participants with KOA were also grouped based on presence or absence of resting pain (RP) levels reported prior to the 6MWT via the NRS, a common method of stratifying chronic pain patients. The model was run again using this classification and permutation testing was again performed by shuffling group affiliation 10,000 times.[52]

In a secondary analysis, we isolated changes in FC while accounting for functional capacity as measured by distance walked during the 6MWT. In this analysis, distance walked was included as an additional fixed effect, again assessing the interaction of group and epoch (beginning versus end of the 6MWT) while including subject as a random effect. This accounts for potential differences in functional capacity and physiology which may occur due to different walking speeds. This analysis was performed using both MEP and RS groupings.

### Statistical methods for behavioral measures and questionnaires

Statistics for behavioral measures and questionnaire data were computed with R (R Foundation for Statistical Computing, Vienna, Austria). Behavioral measures (distance walked, change in pain rating after 6MWT) were calculated based on presence of MEP during the 6MWT and by presence of RP prior to the start of the 6MWT. A one-way ANOVA was used to determine differences between groups with Tukey’s method for post hoc comparisons. Welch’s method was used when the assumption of equal variances was violated and the Kruskal-Wallis test was used as a non-parametric alternative to ANOVA. Figures were generated using the ggplot2 package in R (R Core Team, 2026) [83] and GraphPad Prism (GraphPad Software, Boston, MA, USA).

Questionnaire data was also analyzed based on presence or absence of MEP. Group demographic and participant responses were compared using t-tests for continuous data, with the Wilcoxon Ranked Sum test used as a non-parametric alternative. *X*^2^ tests were used for all categorical data.

## Results

Forty-nine patients with KOA and 27 controls completed the six-minute walk test (6MWT) and had suitable data for analysis. Patients were divided based on presence or absence of MEP into an Increaser group (*n* = 20, 9 female, average age 68.4(5.5) years (SD), **Table 1**) and Stable group (*n* = 29, 21 female, average age 67.4(7.0) years, **Table 1**). The Increaser group reported an average increase of 3.1/10 on the NRS due to the walk test, which was statistically different from pain just prior to the 6MWT (*t* = 8.74, *p* < 0.001). Patients were also divided based on pain rating just before starting the 6MWT while at rest (“resting pain,” RP), in line with common pain assessment strategies in research and clinical practice. Participants reporting pain prior to starting the task were assigned to the Resting Pain group (RP+, *n* = 22, 14 female, average age 67.91(6.83) years) and participants with no pain prior to starting the task were assigned to the No Resting Pain group (RP–; *n* =27, 16 female, average age = 67.7(6.15) years). There were no differences in age, gender distribution, BMI, or duration of pain between the two MEP groups and between the two RP groups. Additional demographic information, including self-reported function, is given in **Supplemental Table 2**.

**Table 1:** Pain and functional assessments based on movement-evoked pain and resting pain subgroups.

|  | **Increaser group** | **Stable group** | ***p*** | **Resting Pain (RP+)** | **No Resting Pain (RP-)** | ***p*** |
|---|---|---|---|---|---|---|
| n□□ | 20 | 29 | NA | 22 | 27 | NA |
| sex (female/male)* | 9/11(45%/55%) | 21/8(72%/28%) | 0.10 | 14/8 (64%/36%) | 16/11(59%/34.375%) | 0.76 |
| Age | 68.4 (5.53) | 67.38 (7.00) | 0.59 | 67.91 (6.83) | 67.70 (6.15) | 0.91 |
| BMI | 29.92 | 29.34 | 0.75 | 31.14 (7.58) | 28.30 (4.24) | 0.13 |
| Pain duration (years) | 5.53 (3.54) | 6.14 (3.50) | 0.52 | 5.66 (3.78) | 6.07 (3.30) | 0.75 |
| Assigned to RP+ group* | 12(60%) | 10(34.5%) | 0.14 | NA | NA | -- |
| Worst pain intensity of last 7 d (NRS) | **7.58 (1.30)** | **5.76 (2.68)**□ | **0.02** | **7.43 (1.83)** | **5.74 (2.55)** | **0.02** |
| Average pain intensity of last 7 d (NRS) | **5.50 (1.79)** | **3.93 (2.25)** | **0.01** | **5.41 (1.79)** | **3.89 (2.29)** | **0.01** |
| 6-min walk distance | **1153.90 (242.08)** | **1364.02 (323.58)** | **0.01** | **1158.32 (193.08)** | **1375.98 (351.40)** | **0.01** |
| Pain rating prior to starting 6MWT (NRS) | **2.00 (2.10)** | **0.86 (1.51)** | **0.04** | **2.95(1.65)** | **0 (0.0)** | **<0.001** |
| Average pain change during 6MWT (increaser only) | **3.1(1.59)** | **0** | **<0.001**<sup>‡</sup> | 1.64 (1.97) | 0.96 (1.70) | 0.12 |
| KOOS walking pain (KOOS item) | 1.37 (0.76) | 1.07 (0.96) | 0.22 | 1.33 (0.73) | 1.08 (1.00) | 0.29 |

Pain, function and self-report values for the groups based on movement-evoked pain. Group values are given as mean (standard deviation). Differences between groups were assessed with t-tests for continuous variables (non-parametric alternative: wilcoxon rank sum) and *X*<sup>2</sup> tests for categorical variables (denoted by \*).
<sup>‡</sup> ***p*** value indicates difference from zero.
NRS, numeric rating scale; KOOS, knee injury and osteoarthritis outcome score.

Some participants were excluded due to technical problems or, in a small group, pain improvement during the walk. There were no differences between the included and excluded participants in terms of age, BMI, resting pain, distance walked during the 6MWT, change in pain after the 6MWT, or gender distribution. (**Supplemental Table 1**)

### MEP is associated with dorsolateral prefrontal – premotor connectivity

fNIRS was used to measure brain activity during the 6MWT. To capture changes in FC associated with walking, differences between the two minutes representing the end and start of the 6MWT were calculated (**Figure 1A**). The interaction between MEP group assignment and connectivity change was estimated with group contrasts of the connectivity differences, shown in **Figure 2**. The Increaser group displayed a smaller connectivity change at the end of the 6MWT between the left premotor cortex (PMC) and left dorsolateral prefrontal cortex (dlPFC) relative to patients without MEP. Relative to controls, the increaser group displayed a larger connectivity change within the left PMC and the stable group displayed a smaller connectivity change relative to control subjects within the left primary sensory cortex (S1). Connectivity strengths, hemoglobin species, and optode locations are given in **Table 2**.

**Figure 2:**
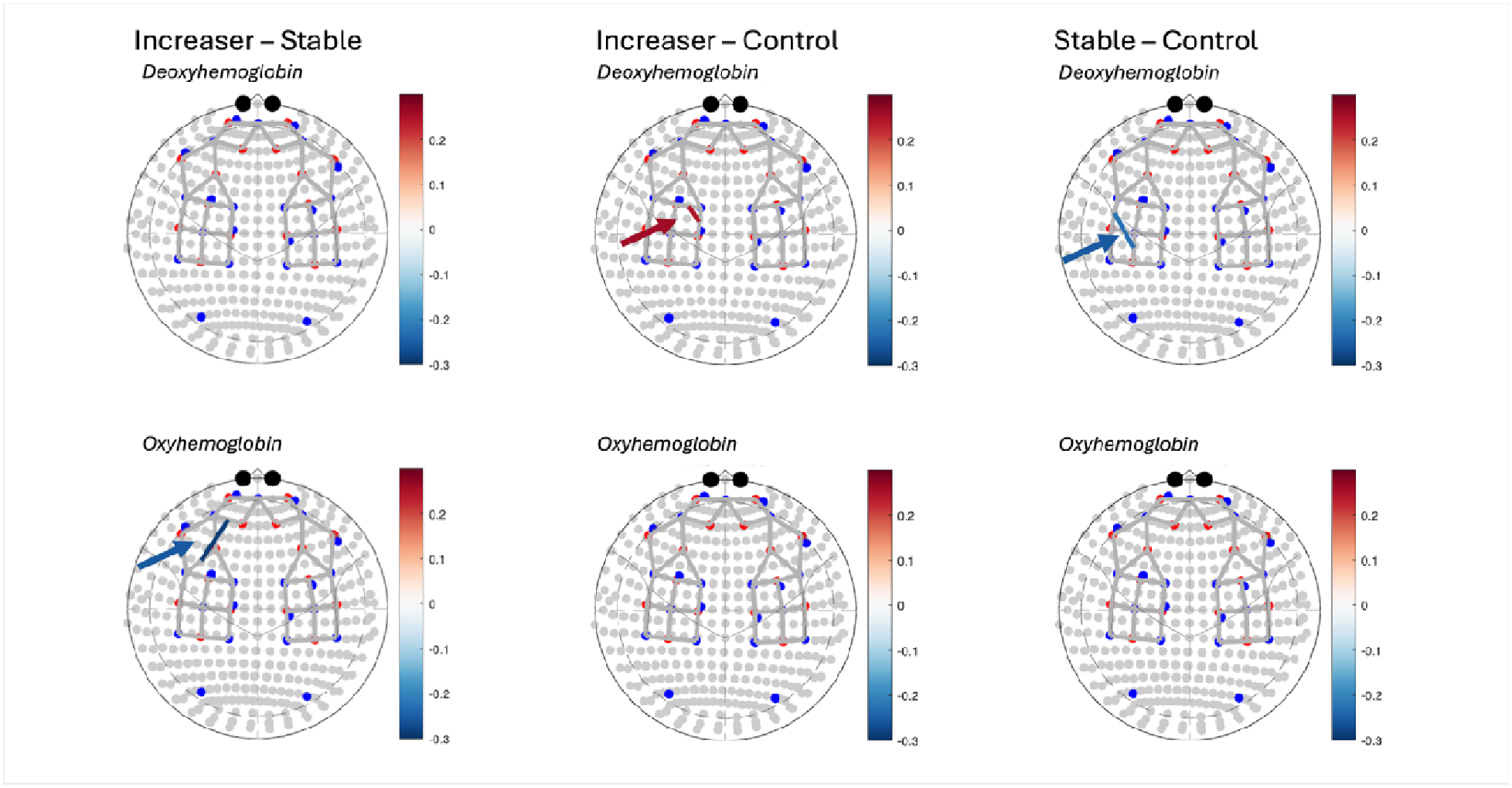
Functional connectivity differences between groups when stratified by presence of movement-evoked pain. Patients with a movement-evoked increase in pain (increaser group, n = 20) display a smaller change in connectivity after walking between the premotor cortex and dlPFC relative to patients without movement-evoked pain (stable group, n = 29). Relative to the control group, patients with movement-evoked pain display a larger increase in connectivity after walking within the premotor cortex. Patients in the stable group display a smaller change in connectivity after walking within the primary sensory cortex relative to control subjects. Connectivity strength is based on Z value.

**Table 2:** Significant Connections for Between- and Within-Group Contrasts for Model 1.

| **Between Group Differences** | **Hemoglobin species** | **Z** | **t** | **p<sub>adj</sub>** |
|---|---|---|---|---|
| **MEP analysis Increaser > Control** |  |  |  |  |
| Left PMC <> Left PMC (S01D02-S04D02) | HbR | 0.24 | 8.40 | < 0.001 |
| **MEP analysis Increaser > Stable** |  |  |  |  |
| Left dlPFC <> Left PMC (S13D13-S15D05) | HbO | -0.29 | -11.55 | < 0.001 |
| **MEP analysis Stable > Control** |  |  |  |  |
| Left S1 <> Left S1 (S02D03-S15D05) | HbR | -0.23 | -10.38 | < 0.001 |
| **RP analysis RP+ > Control** |  |  |  |  |
| Right dlPFC <> Left M1 (S11D11-S08D08) | HbR | 0.28 | 13.74 | < 0.001 |
| **RP analysis RP+ > RP–** |  |  |  |  |
| Left S1 <> Right SI (S03D05-S05D06) | HbO | -0.17 | -12.91 | < 0.001 |
| **RP analysis RP– > Control** |  |  |  |  |
| Left S1 <> mPFC (S01D01-S13D12) | HbR | -0.22 | -6.08 | < 0.001 |
| Left S1 <> Right S1 (S03D05-S05D06) | HbO | 0.17 | 13.05 | < 0.001 |
| **Within Group Differences (Main Effects)** |  |  |  |  |
| **MEP analysis Increaser** |  |  |  |  |
| Left PMC <> Right PMC (S04D02-S09D07) | HbR | 0.13 | 6.49 | < 0.001 |
| **MEP analysis Control** |  |  |  |  |
| Right M1 <> Right dlPFC (S08D08-S11D11) | HbO | -0.16 | -10.09 | < 0.001 |
| **RP analysis RP–** |  |  |  |  |
| Left M1 <> R S2 (S04D02-S07D08) | HbR | -0.12 | -7.09 | <0.001 |
| Left SI <> Left mPFC (S01D01-S13D12) | HbR | -0.14 | -5.24 | < 0.001 |
| Left SI <> Right SI (S03D05-S05D06) | HbO | 0.13 | 14.32 | < 0.001 |
| **RP analysis Control** |  |  |  |  |
| Right M1 <> Right dlPFC (S08D08-S11D11) | HbR | -0.16 | -11.80 | < 0.001 |
| Left SMG <> Right MI (S03D03-S08D08) | HbO | -0.10 | -8.00 | < 0.001 |

Above threshold connections for Models 1 and 2 and main group effects for each. Source (S)-detector (D) channel pairs in parentheses correspond to montage numbering in Figure 1A.
PMC, premotor cortex; dlPFC, dorsolateral prefrontal cortex; S1, primary sensory cortex; M1, primary motor cortex; SII, secondary sensory cortex; mPFC, medial prefrontal cortex

### Sensorimotor connectivity differentiates KOA patients with and without current resting pain

The interaction between RP group assignment and connectivity change is shown in **Figure 3**. The RP+ group displayed a smaller change in connectivity between the right and left primary motor cortex (M1) relative to the RP– group. Relative to controls, the RP+ group displayed a larger increase in connectivity within the right M1 and right dlPFC. The RP– group displayed a smaller change in connectivity between the left S1 and the left medial prefrontal cortex (mPFC) and a larger change in connectivity between the left and right S1. Connectivity strengths, hemoglobin species, and optode locations are given in **Table 2**.

**Figure 3:**
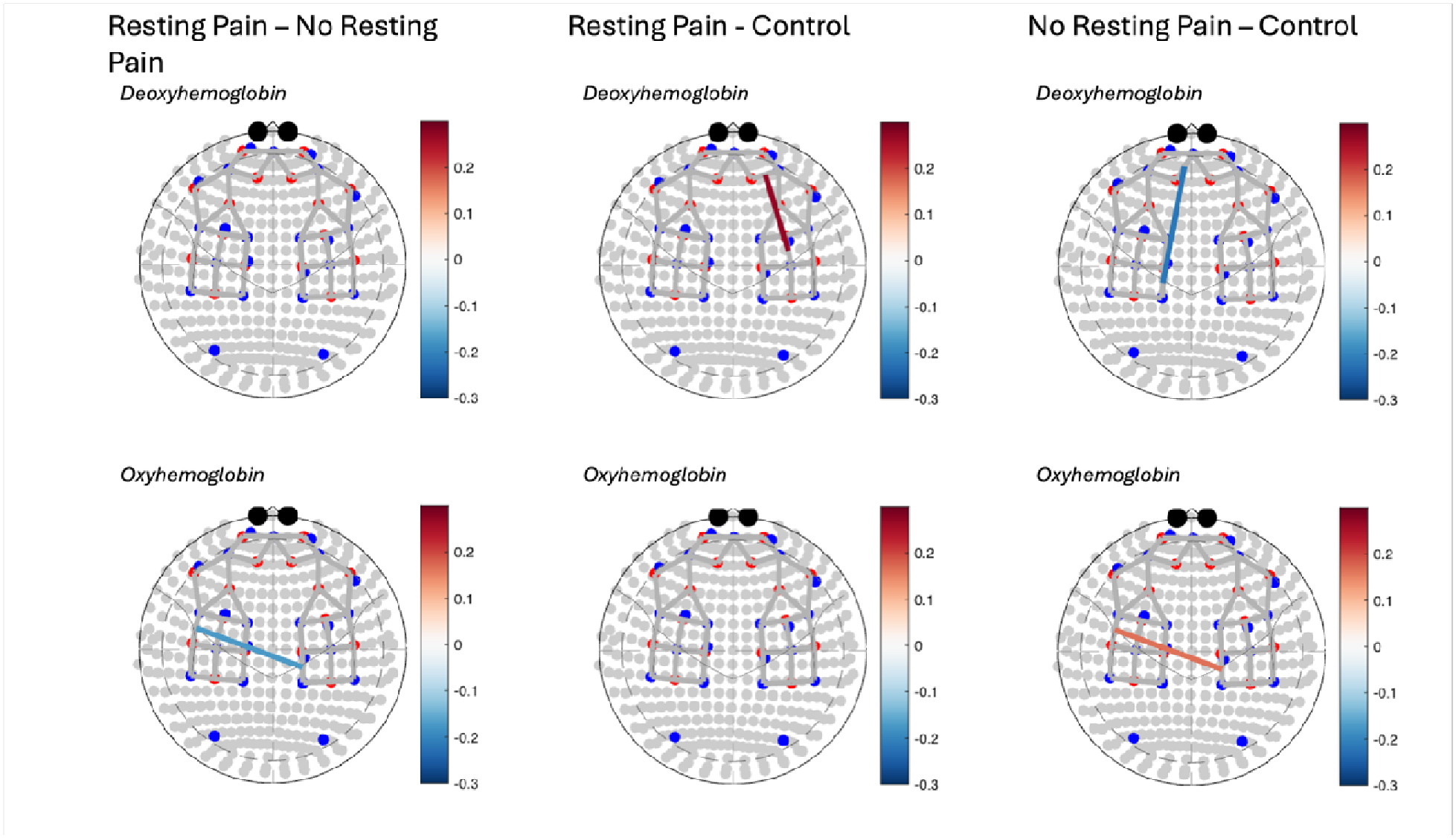
Functional connectivity differences between groups when stratified by presence of resting pain. Patients with resting pain (RP+ group, n = 22) display reduced connectivity change between the right and left primary sensory cortex relative to patients without resting pain (RP– group, n = 27). Relative to controls, patients with resting pain display a greater change in connectivity between the right dlPFC and the right primary motor cortex. Patients without resting pain display a smaller change in connectivity between the left mPFC and the left S1 and a greater change in connectivity between the left and right primary sensory cortices relative to controls. Connectivity strength is based on Z value.

### Within group walking-associated FC changes

Within MEP-based groups, only the Increaser and control group displayed significant connectivity changes during the 6MWT (**Figure 4**). The Increaser group displayed greater connectivity between the left PMC and right PMC at the end of the 6MWT. The control group displayed reduced connectivity between the right M1 and the right dlPFC after walking.

**Figure 4:**
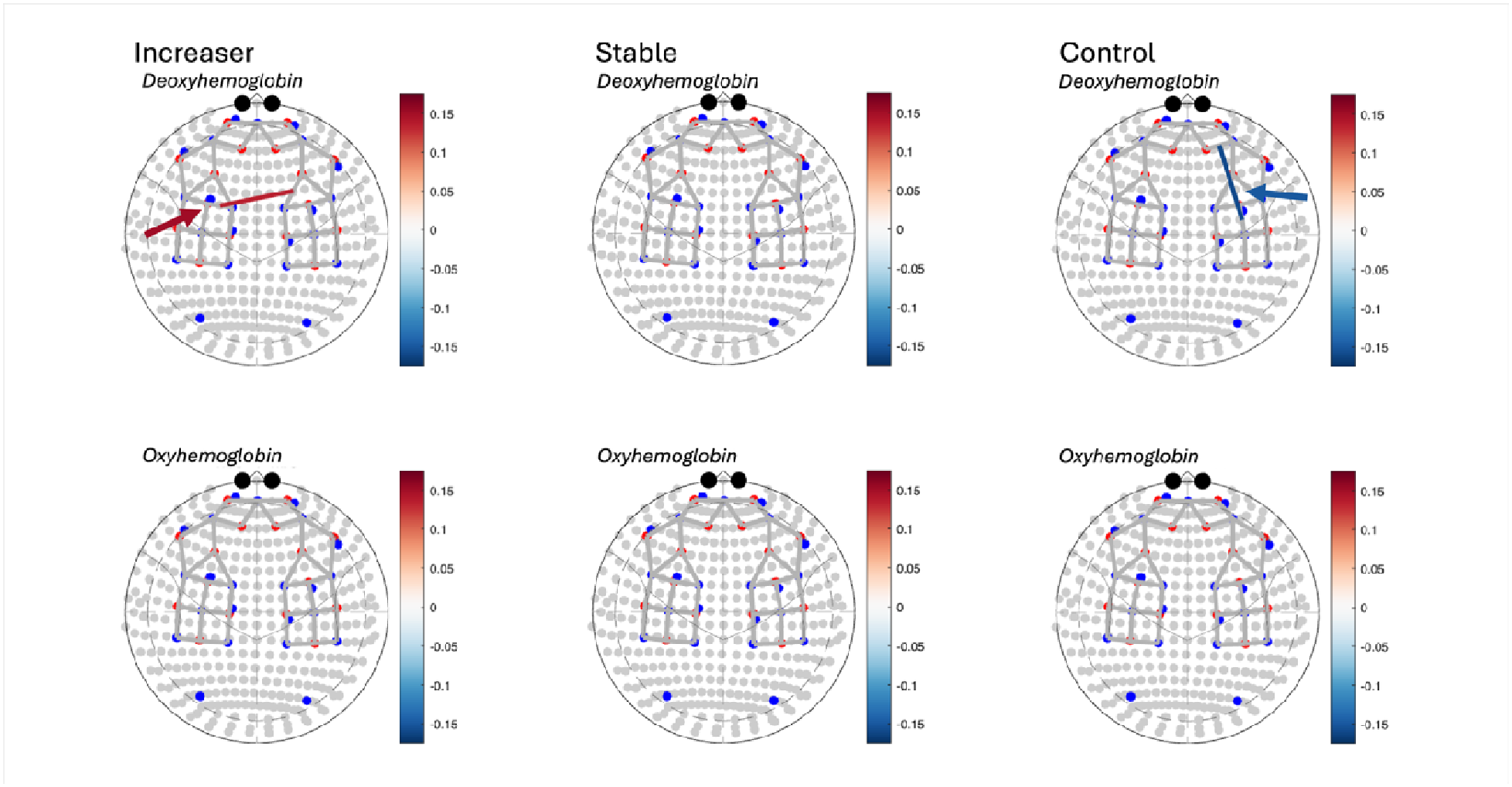
Main effect of group when stratified by presence of movement-evoked pain. Patients in the increaser group displayed an increase in connectivity between the left premotor cortex and right premotor cortex after walking. The control group displayed a reduction in connectivity between the right primary motor cortex and the right dorsolateral prefrontal cortex after walking. Connectivity strength is based on Z value.

When participants were grouped by RP reported prior to the 6MWT, there were no connectivity changes between the beginning and the end of the 6MWT. The RP– group displayed increased connectivity between the left and right SI. The RP– group displayed decreased connectivity between the left SI and the left mPFC and the left M1 and the right secondary sensory cortex. The control group displayed a reduction in connectivity between the right M1 and the right dlPFC and the left supramarginal gyrus and right M1 (**Supplemental Figure 1**).

Connectivity strengths, hemoglobin species, and optode locations for both groupings are given in **Table 2**.

### Distance walked during 6MWT differs between pain groups

Distance walked during the 6MWT was compared between groups when patients were stratified by presence of MEP and RP. In the MEP analysis, patients in the Increaser group walked significantly less than both the Stable and Control groups (**Figure 5A and Table 1** *F* =13.78, *p* <0.0001; Increaser vs Stable: *p_adj_* =0.02; Increaser vs Control: *p_adj_* < 0.0001), but there was no difference in distance walked between the Stable group and the Control group (*p_adj_* = 0.12). When stratified according to RP, the RP+ group walked significantly less than the RP– and the Control groups (**Figure 5B** and **Table 1**, *F* = 11.11, *p* <0.0001; RP+ vs RP–: *p_adj_* < 0.03; RP+ vs Control: *p_adj_* < 0.0001). There was no difference in distance walked between the RP– group and the Control group (*p_adj_* = 0.28).

**Figure 5:**
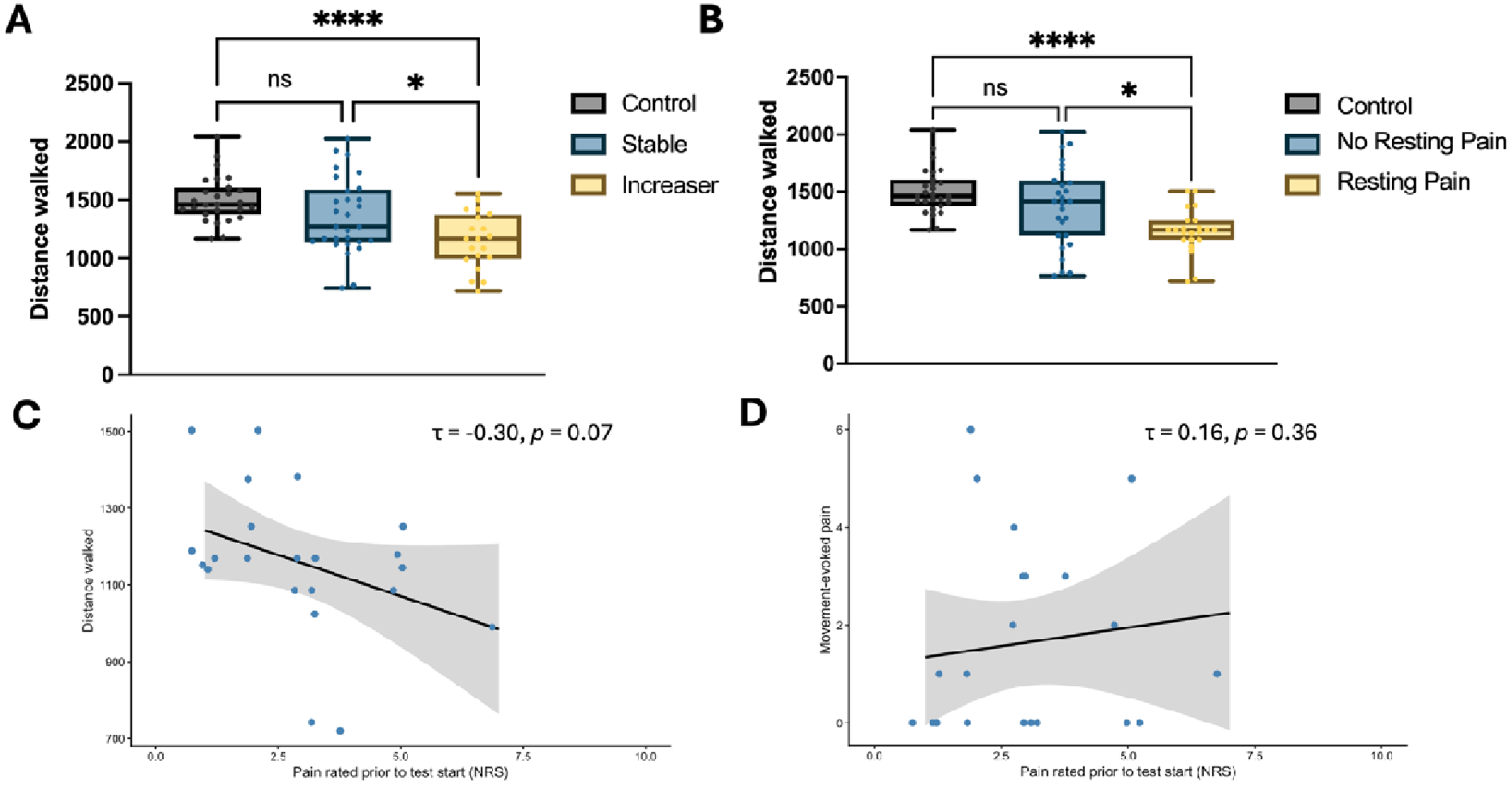
Distance walked varies based on pain assessment method and severity of rated pain. A) When participants are divided based on presence of movement-evoked pain (left), those with an increase in pain walked less distance than those without a pain increase and the control group. B) When divided based on rated pain severity at visit start, those with pain at rest prior to starting the 6MWT (”Resting Pain”) walk less far than other patients and controls. C) Level of rated pain prior to the start of the 6MWT (within Resting Pain group only) does not correlate with distance walked D) nor level of movement-evoked pain. (6MWT: six-minute walk test, * indicates p < 0.05, ** indicates p< 0.01, *** indicates p < 0.001, **** indicates p<0.0001, distance walked is given in feet)

Within the RP+ group, pain rating at 6MWT start did not correlate with distance walked (τ = −0.30, *p* = 0.07, **Figure 5C**) and there was no relationship between intensity of RP and amount of MEP experienced during the 6MWT (τ = 0.16, *p* = 0.36, **Figure 5D**).

### Controlling for walk distance, left dlPFC - left PMC connectivity correlates with MEP

To control for physical ability differences between pain groups measured as differences in walking distance, the MEP model was then rerun with walk distance as a covariate (**Figure 6**). When participants were grouped by presence or absence of MEP, the Increaser group showed a larger change in connectivity between the left dlPFC and left PMC relative to the Stable group. There were no above threshold connections when comparing either patient group with the Control group.

**Figure 6:**
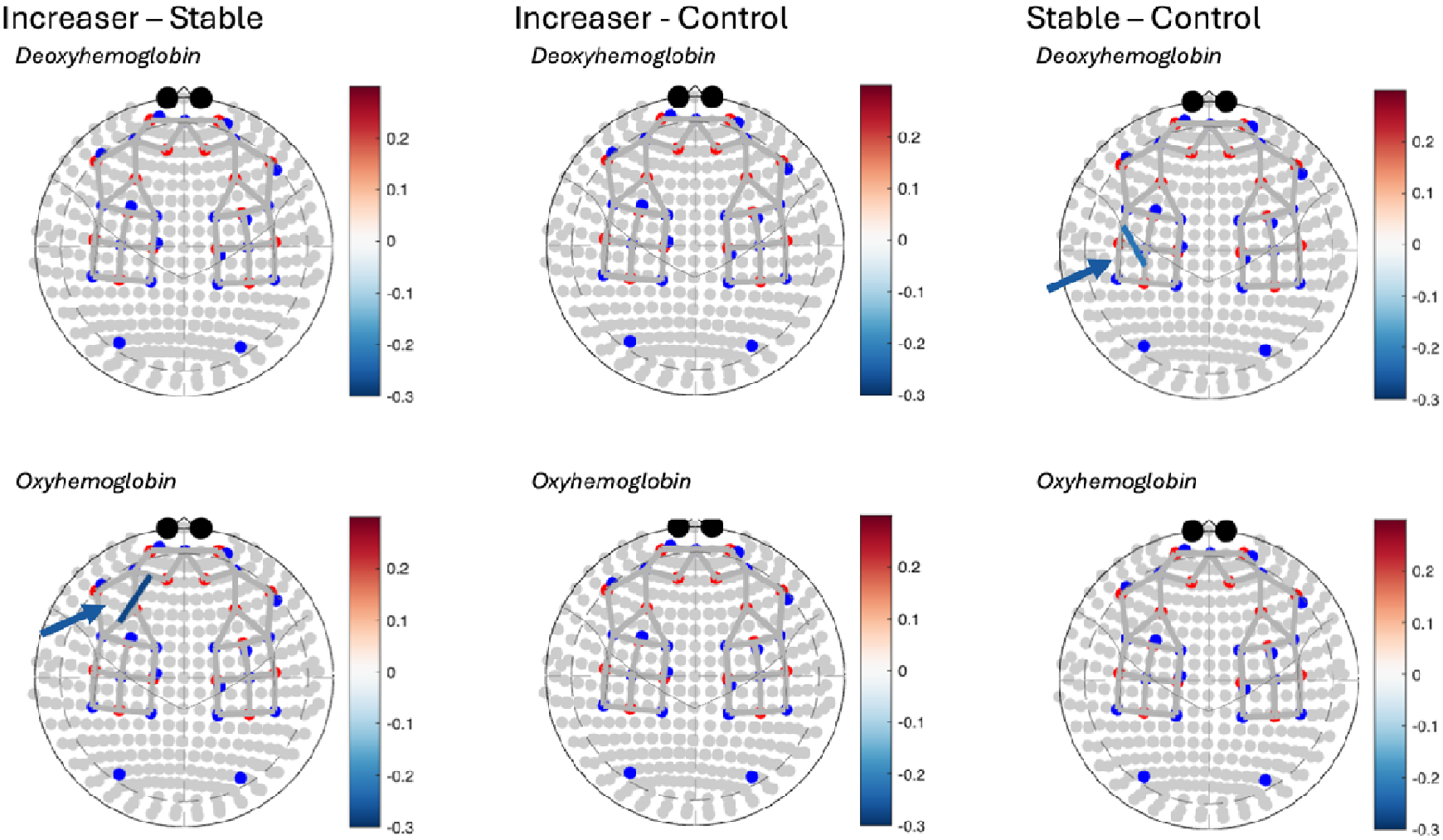
When controlling for distance walked, patients with a movement-evoked increase in pain (Increaser group) display a smaller connectivity change between the start and the end of the test after walking between the dlPFC and premotor cortex relative to patients who do not experience a pain increase while walking (Stable group). There was no difference in walking-related connectivity change between the Increaser and Control groups. The Stable group displays a smaller connectivity change in the left S1 relative to the Control group. Connectivity strength is based on Z value.

When participants were divided based on resting pain, all groups displayed connectivity changes between the same channels when controlling for walk distance as they did when walk distance was not used as a covariate.

Connectivity strengths, hemoglobin species, and optode locations for both groupings are given in **Table 3**.

**Table 3:** Significant Connections for Between- and Within-Group Contrasts for Model 2 (when adjusting for walk distance)

| **Between Group Differences** | **Hemoglobin species** | **Z** | **t** | **p<sub>adj</sub>** |
|---|---|---|---|---|
| **MEP analysis Increaser > Stable** |  |  |  |  |
| Left dlPFC <> Left PMC (S13D13-S15D05) | HbO | -0.28 | -11.16 | < 0.001 |
| **MEP analysis Stable > Control** |  |  |  |  |
| Left S1 <> Left S1 (S02D03-S15D05) | HbR | -0.23 | -10.35 | < 0.001 |
| **RP analysis RP+ > Control** |  |  |  |  |
| Right dlPFC <> Right M1 (S08D08-S11D11) | HbR | 0.28 | 13.49 | < 0.001 |
| **RP analysis RP+ > RP–** |  |  |  |  |
| Left M1 <> Right M1 (S15D05-S05D06) | HbR | -0.17 | -12.56 | < 0.001 |
| **RP analysis RP– > Control** |  |  |  |  |
| Left S1 <> Right S1 (S03D05-S05D06) | HbO | 0.17 | 12.88 | < 0.001 |
| Left M1 <> Left mPFC (S01D01-S13D12) | HbR | -0.22 | -6.03 | < 0,001 |
| **Within Group Differences (Main Effects)** |  |  |  |  |
| **MEP analysis Stable** |  |  |  |  |
| Left dlPFC <> Left PMC (S13D13-S15D05) | HbO | 0.09 | 5.72 | < 0.001 |
| **MEP analysis Control** |  |  |  |  |
| Right M1 <> Right dlPFC (S08D08-S11D11) | HbR | -0.16 | -9.68 |  |
| Left SMG <> Right M1 (S03D03-S08D08) | HbO | -0.10 | -6.89 | < 0.001 |
| **RP analysis RP–** |  |  |  |  |
| Left M1 <> R S2 (S04D02-S07D08) | HbR | 0.12 | -6.85 | < 0.001 |
| Left SI <> Left mPFC (S01D01-S13D12) | HbR | -0.14 | -5.21 | < 0.001 |
| Left SI <> Right SI (S03D05-S05D06) | HbO | 0.13 | 14.00 | < 0.001 |
| **RP analysis Control** |  |  |  |  |
| Right M1 <> Right dlPFC (S08D08-S11D11) | HbR | -0.16 | -11.58 | < 0.001 |
| Left SMG <> Right MI (S03D03-S08D08) | HbO | -0.10 | -7.65 | < 0.001 |

Above threshold connections for Models 1 and 2 and main group effects for each. Source (S)-detector (D) channel pairs in parentheses correspond to montage numbering in Figure 1A.
PMC, premotor cortex; dlPFC, dorsolateral prefrontal cortex; S1, primary sensory cortex; M1, primary motor cortex; SMG, supramarginal gyrus, S2, secondary sensory cortex.

### Within-group main effects of walking when accounting for distance walked

When accounting for distance walked, only the Stable and Control groups displayed significant connectivity changes associated with walking when patients were stratified by presence of MEP (**Figure 7**). The Stable group displayed an increase in connectivity between the left dlPFC and the left PMC. The Control group displayed reduced connectivity between the right M1 and the right dlPFC and reduced connectivity between the left supramarginal gyrus and right M1.

**Figure 7:**
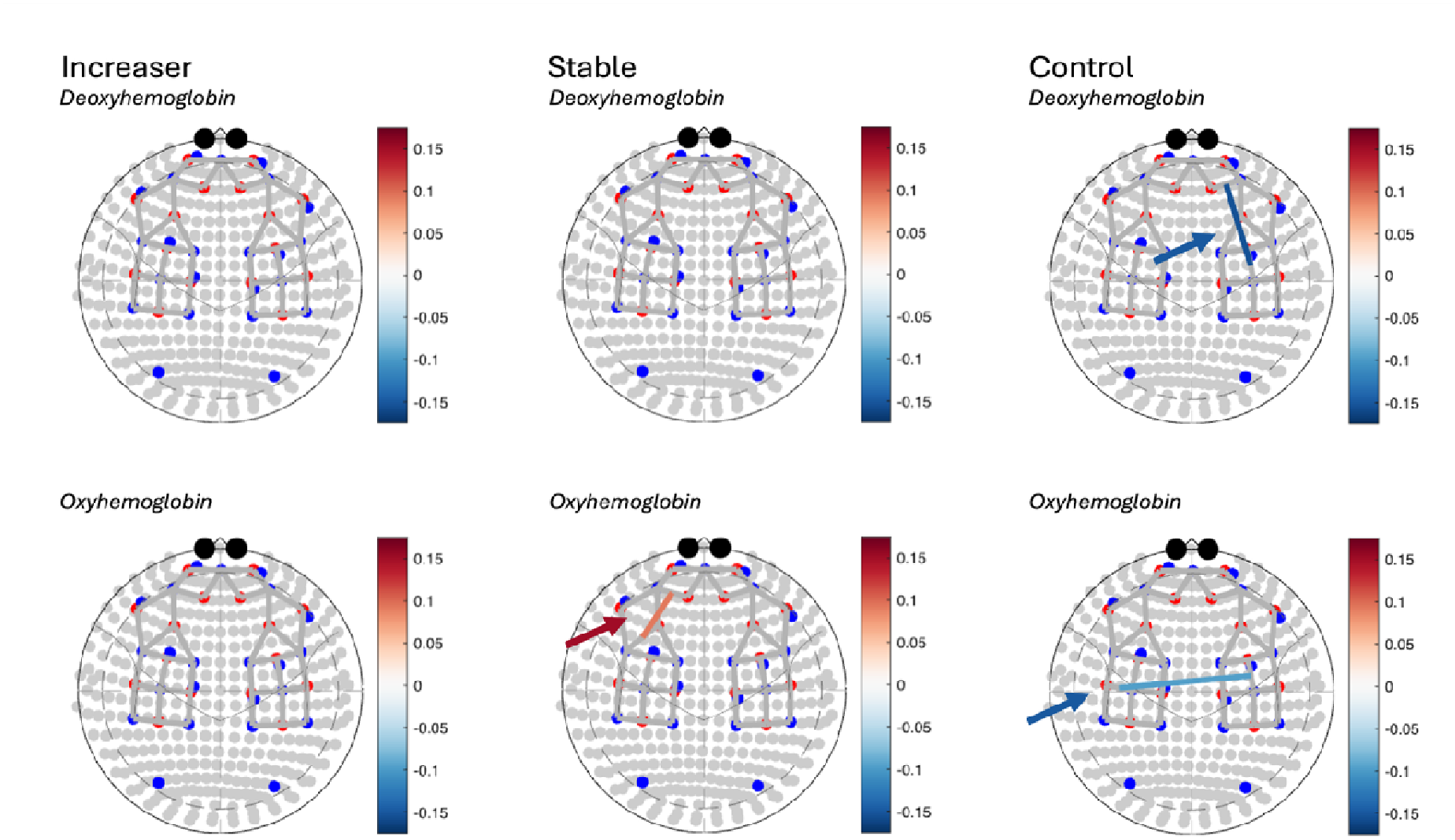
Main effect of group when stratified by presence of movement-evoked pain. When controlling for distance walked, the stable group displayed an increase in connectivity between the left dlPFC and left premotor cortex. The control group displayed a decrease in connectivity between the right primary motor cortex and the right dorsolateral prefrontal cortex and a decrease in connectivity between the left supramarginal gyrus and the right primary motor cortex after walking. Connectivity strength is based on Z value (color gradient).

When participants were divided based on resting pain, all groups displayed connectivity changes between the same channels when controlling for walk distance as they did when walk distance was not used as a covariate.

Connectivity strengths, hemoglobin species, and optode locations for both groupings are given in **Table 3**.

### Questionnaire results

Patient-reported outcomes measuring physical function indicated differences between patient groups. The Increaser group reported lower physical function (KOOS activities of daily living subscale, t = −2.4552, p = 0.02; PROMIS physical function score, z = −2.61, p = 0.01) and reported more overall pain than the Stable group (resting pain now: z= −2.45, p = 0.01, worst pain last 7 days: z = −2.34, p = 0.02, average pain last 7 days: t = 2.71, p = 0.01).

## Discussion

Despite its clinical significance, neural mechanisms underlying MEP remain poorly understood due to limitations in neuroimaging techniques and reliance on pain assessment at rest. We measured cortical activity with fNIRS during walking in KOA to assess FC changes related to MEP while accounting for increasing pain over time. We find that participants who experience MEP display a smaller increase in connectivity between the left PMC and dlPFC relative to patients without MEP, even when controlling for walking performance, consistent with our hypothesis. In contrast, stratification by RP at the start of the walk, consistent with clinical practice, revealed differences in FC between the left and right S1. MEP-related FC differences and RP-related FC changes in M1 remained after accounting for physical ability (6MWT distance). These findings suggest that MEP and resting pain involve distinct cortical processes, with MEP involving prefrontal-sensorimotor connectivity and resting pain involving primarily sensorimotor connectivity.

Patients with MEP (Increasers) showed a smaller increase in dlPFC-PMC FC during walking compared to those without (**Figure 2**), driven by increases in the Stable group (**Figure 7**, Model 2). Together with reduced S1 FC in the Stable group relative to Controls (**Figure 2**), these patterns may reflect greater allocation of cognitive resources to walking and less to pain inhibition in the Increaser group, as dlPFC-PMC connectivity may represent pain inhibition. Both the PMC and dlPFC contribute to pain modulation, with the dlPFC implicated in top-down pain modulatory processes,[48,75] especially during dual-task conditions.[1,20,21,63] Painful walking during the 6MWT may represent a dual-task condition, as participants maximize walking distance while managing pain,[60] representing a trade-off between pain-directed and goal-directed behavior[37]. The PMC contributes to motor planning during dual-tasking[9,12,16,63] and the dlPFC is involved in cognitive processing and attentional control.[26,42,74] Maintaining attention on walking rather than pain may support improved function.[8,25,38,65] This is illustrated by the Stable group walking farther than the Increaser group, although attention was not directly measured (**Figure 4**).[19,37]

Conversely, stratification by RP before the 6MWT revealed FC differences primarily involving motor and sensory regions, driven by increased FC between the right and left primary sensory cortex in patients without RP. This is in contrast to the MEP groups, which were differentiated by connectivity involving the dlPFC and PMC, suggesting that MEP may engage higher-order pain processing to a greater extent than resting pain during a motor task.

Differences in FC related to RP and MEP suggest that they are associated with distinct cortical processes, consistent with the multidimensional nature of pain and the lack of correlation between RP and MEP in our sample (**Figure 5D**), a phenomenon also reported elsewhere in the literature.[66] During prolonged movement, pain might increase, decrease, or remain stable, and the temporal aspect of pain change relates to levels of pain interference.[11] Despite this, many studies do not assess MEP.[39] Our findings illustrate the utility of measuring pain in multiple contexts to capture its impact on function. While cortical activity during walking may involve processes beyond pain, such as movement-related fear or attention, these factors also contribute to MEP and its underlying neural activity.

We assessed our data for changes in connectivity associated with walking-related pain in both HbO and HbR. Each hemoglobin species reflects local cortical activity, with HbO concentrations[40] rising as blood flow is increased locally in response to higher energy demands of active cortex and HbR concentrations decreasing due to local hyperemia and the resulting excess delivery of oxygenated blood.[40,64] HbO has a higher signal-to-noise ratio but is more susceptible to physiologic noise, whereas HbR reflects a more spatially specific response.[64] While HbO- and HbR-derived FC maps are similar, differences suggest they capture distinct temporal dynamics.[88] Including both HbO and HbR signals is a strength of our study.

Other fNIRS studies have investigated the role of the dlPFC in gait and KOA, however to our knowledge this is the first time brain activity associated with MEP has been measured during painful movement (walking) in patients with KOA. Healthy older adults exhibit larger increases in prefrontal cortex activity as task complexity increases compared to younger adults,[13,33,58] an effect modulated by grey matter volume loss.[82] Chronic pain may further alter dlPFC responses to cognitive and motor task demands.[75] Walking while managing levels of KOA pain may represent a complex task that engages dlPFC to PMC circuitry involved in attention, motor planning, and pain modulation. One possible explanation is that participants in the Stable group allocated greater attentional resources to walking than to pain, although attention was not directly measured. A recent study of patients with KOA found that those with signs of central sensitization showed reduced left dlPFC activation during walking compared to those without.[49] This aligns with our findings, as patients with central sensitization tend to exhibit higher MEP,[29] suggesting that greater pain sensitivity may be associated with altered dlPFC function during walking. Additionally, dlPFC activity correlates with pain severity during painful pressure stimuli in KOA,[62] further supporting a relationship between dlPFC function and pain. Differences between studies may also reflect methodological differences, as prior work primarily assessed regional activation whereas we examined functional connectivity. While our results suggest that the dlPFC plays a role in movement-evoked KOA pain, additional studies are needed to clarify its role.

Consistent with prior work, pain was associated with functional impairment and self-reported function. Participants with MEP walked less far during the 6MWT than those without. Despite likely protective mechanisms, Stable participants walked less far than Controls. The same pattern was observed in the RP groups; participants in the RP+ group walked shorter distances, and Controls again walked the farthest. Despite differences between patient groups during the 6MWT, there was no difference between groups in KOOS walking pain (**Table 1**), based on either MEP or RP. This likely reflects adjustment of activity levels at home based on walking-related pain, resulting in similar pain responses to less activity in the Increaser and RP+ group. This is supported by the Stable group’s report of greater physical function (**Table S2**) and highlights limitations of recalled patient-reported physical activity, emphasizing the need to better characterize MEP in lab settings and to measure MEP in clinical environments, rather than relying on self-report measures alone.

Although stratification by MEP and RP was intended to isolate neural correlates associated with each, the FC differences we found likely reflect a complex set of experiences including baseline pain level, functional ability, attention, fear of pain, or motivation. However, these aspects of the 6MWT highlight the complex nature of MEP, which is undoubtedly influenced by these factors in both this study and real-world settings. To isolate pain-related differences during the 6MWT, we assessed FC change between the beginning and end of the test and included a pain-free control group. We next included walk distance to account for differences in physical performance, confirming differences in connectivity between the Increaser and Stable groups (**Figure 6**) and the RP+ and RP– groups. While the 6MWT distance measures functional capacity in KOA,[17,18,68] it may not completely capture physiological differences associated with different fitness levels. Questionnaire data collected suggest that participants in the Stable and Control groups engage in more physical activity, leading to greater fitness and concomitant changes in brain structure and function. However, we have taken multiple steps to limit confounds including physical ability, cardiopulmonary noise, and movement artifact, limiting their effect on our findings.

fNIRS is an excellent tool to measure cortical hemodynamic activity and estimate neural activity during mobility tasks, but it is subject to artifacts arising from physiological processes associated with moving, such as changes in respiratory rate and heart rate.[56] To limit these effects, we first compared changes in FC at different points during the walking task rather than comparing to FC at rest. Second, to account for physiologic changes unrelated to cortical activity, we used short separation channels, which measure superficial changes in oxygenation of blood in the scalp, [87] and performed permutation testing to estimate null distributions accounting for exercise-associated changes. We believe these multiple steps have significantly limited the impact of physiological artifact on our findings. Although better suited to studies of MEP than fMRI given portability, fNIRS has limited penetration depth and spatial resolution for measuring hemodynamic activity, restricting measurement to depths of 1-2 cm with spatial discrimination of approximately 3 cm.[2,79] Due to these limitations, deeper structures relevant to chronic pain, such as the thalamus, anterior cingulate cortex, insular cortex, and putamen cannot be imaged with fNIRS, though they are likely to be relevant to our task.[4,5,14]

Our results advance understanding of cortical activity associated with MEP and other movement-related processes in KOA which might limit function, providing initial evidence that MEP involves a cortical activity pattern distinct from RP. Regions identified in this study, such as the dlPFC and PMC, could serve as targets for brain-based interventions aimed at reducing MEP, a clinically significant contributor to functional limitation in chronic pain, including KOA.[10,11] Conversely, targeting M1 may be more effective at improving pain for individuals with KOA who experience high levels of pain at rest. Finally, our findings show that MEP engages different cortical regions than resting pain and underscores its importance as a treatment target and the need to measure pain in multiple contexts, both in the lab and the clinic.

## Acknowledgements

This study was supported by the University of Pittsburgh and the National Institutes of Health (NINDS K23NS123429, T32GM075770). Recruitment via Pitt+Me was supported by the National Institutes of Health through Grant Number UL1 TR001857, KL2 TR001856, and/or TL1 TR001858. Computational resources were provided in part by the University of Pittsburgh Center for Research Computing and Data, RRID:SCR_022735, through the resources provided. Specifically, this work used the HTC cluster, which is supported by NIH award number S10OD028483. The authors have no conflicts of interest to declare.

## Data availability statement

Data presented in this paper is available upon reasonable request.

