## Supplemental Table 1 for "Dorsolateral prefrontal to premotor cortex connectivity predicts movement-evoked chronic musculoskeletal pain"

**Supplemental Table 1: Demographic Differences Between Included and Excluded Participants**

|  | Excluded Participants ^a^ | Participants included in MEP analysis | *p* |
| --- | --- | --- | --- |
| n | 14 | 76 |  |
| age | 70.07(5.09) | 67.26(6.44) | *p* = 0.08 |
| BMI | 31.98(5.95) | 29.63(5.98) | *p* = 0.15 |
| Resting Pain | 0.93(1.49) | 0.85 (1.61) | *p* = 0.47 |
| Pain Change | 1.143(1.51) | 0.82(1.59) | *p* = 0.08 |
| Distance | 1294.04(362.49) | 1358.50(294.09) | *p* =0.54 |
| Gender* | 6 female | 45 female | *p* = 0.26 |

Differences in demographic and primary outcome measures between excluded and included participnats (included participants divided by MEP and NRS groups). Group values are given as mean (standard deviation). Differences between groups were assessed with t-tests for continuous variables (non-parametric alternative: wilcoxon rank sum) and *X*^2^ tests for categorical variables (denoted by *).

^a^Excluded participants due to fNIRS equipment malfunction (removed from both the RP and MEP analyses)
