## Supplemental Figure 1 for "Dorsolateral prefrontal to premotor cortex connectivity predicts movement-evoked chronic musculoskeletal pain"

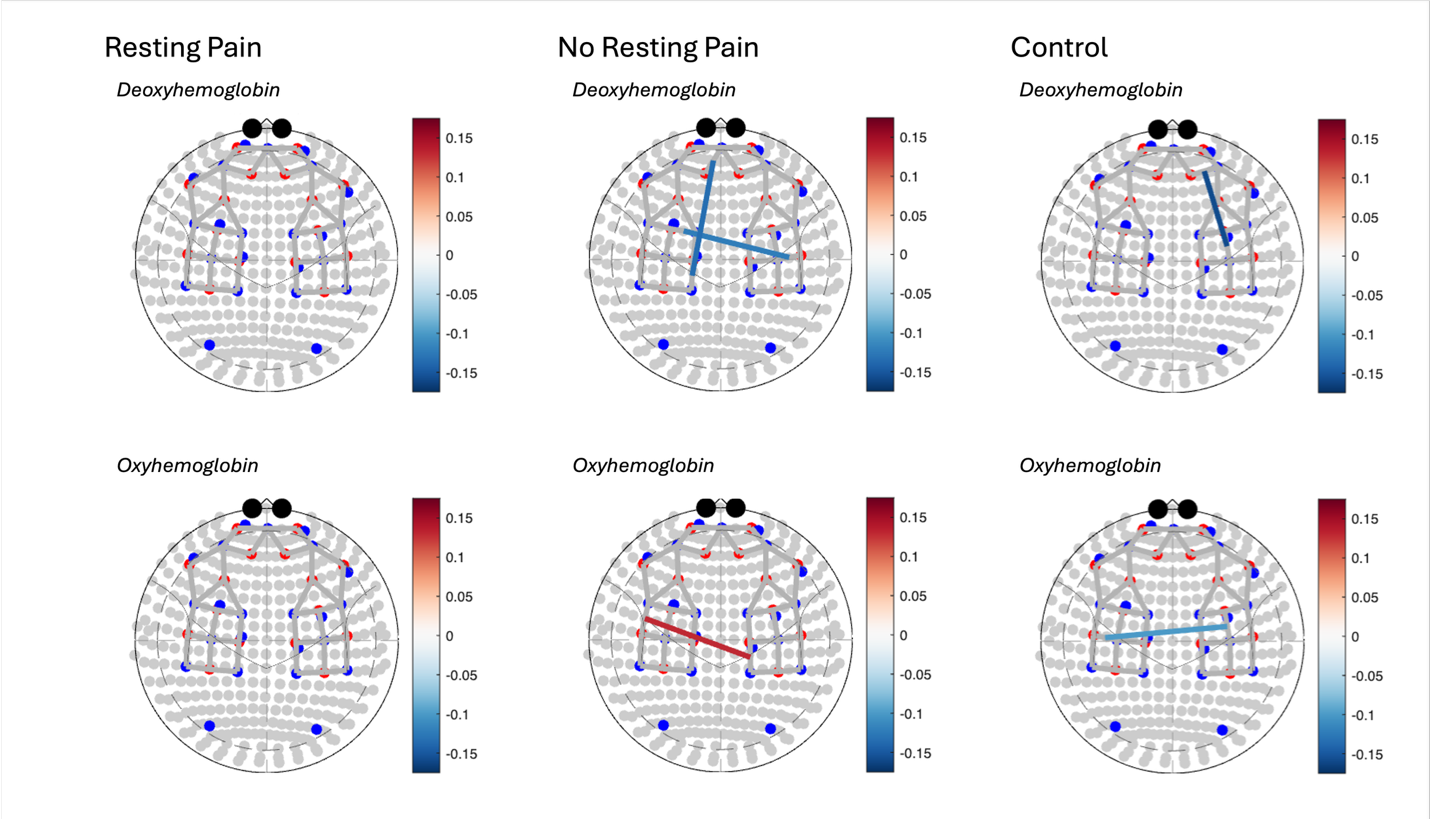

Supplemental Figure 1: Main effect of group when stratified by presence of resting pain. Patients with resting pain did not display a change in connectivity between the beginning and the end of the walking test. Patients without resting pain displayed a decrease in connectivity between the left mPFC and left primary sensory cortex as well as the left primary motor cortex and the right secondary sensory cortex at the end of the walk relative to the beginning of the walk. They also displayed an increase in connectivity between the right and left primary sensory cortices. The control group displayed a reduction in connectivity between the right primary motor cortex and the right dorsolateral prefrontal cortex as well as a reduction in connectivity between the right dlPFC and the right primary motor cortex after walking. Connectivity strength is based on Z value.
