## Supplemental Table 2 for "Dorsolateral prefrontal to premotor cortex connectivity predicts movement-evoked chronic musculoskeletal pain"

**Supplemental Table 2: Extended Demographics**

|  | **Increaser group** | **Stable group** | ***p*** | **Resting Pain (RP+)** | **No Resting Pain (RP-)** | ***p*** |
| --- | --- | --- | --- | --- | --- | --- |
| n | 20 | 29 | NA | 22 | 27 | NA |
| KOOS pain | 54.43 (12.45) | 61.19 (17.01) | 0.08 | 54.88 (12.49) | 61.32 (17.34) | 0.15 |
| KOOS symptoms | 47.50 (11.48) | 45.69 (15.67) | 0.64 | 43.50 (14.66) | 48.81 (13.25) | 0.21 |
| KOOS sport and recreation function | 28.27 (17.46) | 37.24 (25.09) | 0.23 | 30.57 (19.61) | 36.03 (24.76) | 0.40 |
| KOOS activities of daily living | **59.81 (15.75)** | **72.08 (19.11)** | **0.02** | 62.77 (18.98) | 70.57 (18.00) | 0.185 |
| KOOS quality of life | 36.57 (17.01) | 40.95 (17.01) | 0.56 | 37.50 (16.84) | 40.51 (17.28) | 0.50 |
| PROMIS physical function (T-score) | **39.94 (5.71)** | **44.81 (7.78)** | **0.01** | **40.62 (6.89)** | **44.61 (7.35)** | **0.03** |
| PROMIS pain intensity (T-score) | 58.47 (7.11) | 55.15 (8.93) | 0.12 | 58.57 (6.79) | 54.83 (9.17) | 0.08 |
| PEG score | 4.73 (1.81) | 3.62 (2.64) | 0.09 | **4.88 (1.72)** | **3.42 (2.66)** | **0**.03 |
| Presence of bilateral symptoms* | 11 (55%) | 12 (41%) | 0.52 | 13 (59%) | 10 (37%) | 0.21 |
| Left/Right side as index knee* | 9/11 (45%/55%) | 14/15 (48%/52%) | 0.65 | 10/12 (45%/55%) | 14/13 (52%/48%) | 0.87 |
| Pain Catastrophizing Scale score | 9.25 (9.48) | 6.55 (7.31) | 0.16 | **10.00 (9.59)** | **5.74 (6.63)** | **0.06** |
| Situational Pain Catastrophizing present*ª (walking/stair climbing) | 12 (60%) | 10 (34%) | 0.14* | **14 (64%)** | **8 (30%)** | **0.04** |
| State Trait Anxiety Inventory, State subscale (after exercise) | 25.65 (7.39) | 25.41(7.14) | 0.93 | 30.73 (7.69) | 29.96 (8.43) | 0.65 |

Pain, function and self-report values for the groups subdivided by current pain intensity assessed at rest at start of the study visit prior to walking. Group values are given as mean (standard deviation). Differences between groups were assessed with t-tests for continuous variables (non-parametric alternative: Wilcoxon rank sum) and *X*^2^ tests for categorical variables (denoted by *).

ªsituational pain catastrophizing is indicated by scores greater than zero.

KOOS, knee injury and osteoarthritis outcome score; PROMIS, patient reported outcome measurement information system; PEG, pain, enjoyment of life and general activity
